# How long is enough? Optimal duration and acceptability of sleep and symptom monitoring in people with MS: a mixed-methods study

**DOI:** 10.64898/2026.12.14.26370475

**Authors:** Tadeg Jemere, Ingrid van der Mei, Cynthia Honan, Bruce V. Taylor, Julie Campbell, Monique Breslin, Samantha Bramich, Kelly Sansom, Travis Cruickshank, Laura L Laslett

**Affiliations:** Menzies Institute for Medical Research, University of Tasmania, Hobart, Australia; College of Health Sciences, Debre Tabor University, Debre Tabor, Amhara, Ethiopia; School of Psychological Sciences, University of Tasmania, Launceston, Australia; Wicking Dementia and Education Centre, University of Tasmania, Hobart, Australia; Centre for Healthy Ageing, Murdoch University, Perth, Australia; Research and Innovation Office, Murdoch University, Perth, Australia

**Keywords:** Acceptability, actigraphy, ecological momentary assessment

## Abstract

**Background:** Actigraphs and ecological momentary assessment methods are increasingly used to study sleep-wake behavior in people living with multiple sclerosis (PwMS). However, evidence regarding the monitoring duration required to provide reliable estimates, and the feasibility and acceptability of monitoring in PwMS, remains limited.

**Methods:** Participants wore actigraphs, completed a sleep diary, and tracked MS symptoms for 21 days. Feasibility was assessed using recruitment, adherence, and completion rates. Acceptability was examined using quantitative and qualitative feedback, including perceived burden, usability, and overall satisfaction. Quantitative data were summarised using descriptive statistics, intraclass correlation coefficients (ICCs), and the Spearman-Brown formula was used to determine optimal duration. Qualitative data was analysed using thematic analysis.

**Results:** Of 43 enrollees (recruitment rate: 62%), 40 people completed the study. Adherence was high during the first two weeks and declined during the third week. Participants rated their experience as good to excellent (actigraphs 95%; symptom tracking 85%) and were willing to use these tools again (85% and 75%, respectively). Participants found actigraphs comfortable and easy to use, and the symptom tracker user-friendly. Ten to 14 days of valid monitoring data provided very good reliability (ICC≥0.8) for most sleep and symptom measures.

**Conclusion:** Actigraphy and symptom tracking to assess sleep and MS symptoms were acceptable to PwMS, with two weeks the maximum feasible period. While shorter monitoring may suffice for large epidemiological studies, 10–14 days of monitoring may be appropriate for most sleep and symptom measures where greater reliability is required, such as clinical trials.

## INTRODUCTION

Good quality sleep is critical for everybody, including people living with multiple sclerosis (MS) (1). Poor sleep is common in people living with MS (PwMS) (2, 3), and has been associated with greater severity of other MS symptoms (4) and lower health-related quality of life (HRQoL) (3, 5). Many MS-related symptoms that disrupt sleep, such as pain, spasticity, nocturia, and fatigue, exhibit day-to-day variability (6) and also mediate the relationship between sleep difficulties and HRQoL (7).

Sleep can be assessed in multiple ways, each with distinct advantages and disadvantages. One common approach is to assess sleep subjectively, using validated questionnaires, such as the Pittsburgh Sleep Quality Index (PSQI) (8). These tools are especially suitable for observational studies and provide insights into sleep patterns over extended periods. However, they may be subject to floor effects and may not capture day to day variation. They are also vulnerable to recall and information bias, which may be exacerbated in some PwMS due to MS-related cognitive difficulties (9). Sleep can also be assessed objectively using measures such as polysomnography (PSG) (10) and actigraphy (11). PSG involves overnight monitoring of brain and muscle activity, eye movements, heart rate and breathing. It is the gold standard for objective assessment of sleep and is used for the formal diagnosis of sleep disorders (10). However, its high cost and intrusive nature (12) can limit feasibility for large-scale studies. Actigraphy uses a watch-like device that continuously monitors body movements and provides information on sleep-wake patterns for extended periods in the natural sleep environment (13). Actigraphs have been validated against PSG in healthy adults (14), and are relatively inexpensive, non-invasive, and simple devices to use (14, 15). Prior research shows that compared to self-reported sleep, actigraphy-measured sleep results provide different but complimentary information regarding sleep in PwMS (16).

Actigraphy studies in PwMS have typically used relatively short monitoring periods, most commonly one week (17), even though some authors suggest longer than 7 days is needed (18). Given the daily variability in MS symptoms (6), the traditional 7-day monitoring period (19) may not be sufficient to provide valid and reliable estimates of sleep-wake patterns in PwMS experiencing poor sleep.

The optimal monitoring duration must balance capturing sleep variability against participant burden. Therefore, identifying an appropriate monitoring duration is important to obtain reliable sleep estimates while maintaining participant compliance. Previous studies examining the reliability of actigraphy in clinical populations and working adults suggest that the reliability of actigraphy-derived sleep estimates varies according to monitoring duration and the sleep parameter assessed, with longer monitoring periods generally providing more stable estimates and the required duration differing across sleep parameters (20, 21). Previous studies also examined whether wrist-worn actigraphy can detect sleep-wake behaviour differences between PwMS and the general community (22, 23). However, the feasibility, acceptability, and optimal monitoring duration of extended actigraphy and symptom monitoring in PwMS remains unclear, as previous studies have typically used short monitoring periods. Knowing how long sleep and MS symptoms need to be assessed has important implications for study design, with insufficient monitoring periods likely to lead to false negative or positive results in clinical trials or observational studies.

Therefore, the aims of this study were to: (1) assess the feasibility and acceptability of wrist worn actigraph devices and daily symptom monitoring using *My SymptoMS*, a symptom tracker web-app; (2) quantify day-to-day variability in sleep and symptom measures collected over 21 days, and (3) determine the minimum monitoring duration required to obtain reliable estimates of sleep and symptom outcomes while minimising participant burden.

## METHODS

### Study design

This study is a single arm mixed-methods cross-sectional observational study, designed to evaluate the feasibility and acceptability of using wrist-worn actigraph devices and a self-report symptom tracking app in PwMS. The University of Tasmania Human Research Ethics Committee approved the study (H0029475). All participants provided electronic informed consent.

### Participants

PwMS were recruited via media opportunities (radio, podcasts) and through targeted advertisements on social media, via MS peer support networks, and existing networks, including MS Australia and Menzies Institute for Medical Research MS Flagship consumer and community engagement committee between June 2025 and April 2026. Inclusion criteria included adults living with MS residing in Tasmania, who had access to email and the internet, were willing to wear a wrist-worn actigraph, use a symptom tracker app, complete an online sleep diary daily for 21 consecutive days and complete online surveys. Exclusion criteria included currently being confined to bed, a recent MS relapse, or change in disease-modifying therapy (within the past three months). Participants were recruited with breadth of experiences in mind, valuing diversity across MS types, age groups, gender, and the presence or absence of self-reported poor sleep quality, to optimise generalisability of results.

### Data collection procedures

Study participants completed an online baseline survey via REDCap, including demographic and clinical characteristics, sleep, and MS symptoms. Participants were provided with actigraph devices along with detailed instructions on wearing the actigraphs, completing a daily sleep diary (via REDCap), and accessing and using *My SymptoMS* application for 21 days. Devices and instructions were provided to participants either in person, or via postal delivery. Links to the sleep diary and *My SymptoMS* web-app were emailed each morning with a follow up email each evening if that day’s sleep diary survey was not complete. Once the 21-day monitoring period was complete, participants were asked to undertake a final survey assessing the acceptability of both actigraph devices and *My SymptoMS*.

### Measures

#### Actigraphy-measured sleep data

A wrist-worn actigraph device (Actigraph model wGT3X-BT) was used to assess sleep-wake behaviour objectively. Participants were instructed to wear the actigraph continuously on whichever wrist they preferred, day and night for 21 consecutive days, except while swimming and bathing. Actigraphs were initialised in ActiLife data analysis software (version 6.15.0) to record at a sampling rate of 60 Hz, with idle sleep mode disabled. Raw data were subsequently downloaded in ActiLife and exported in csv format. Raw actigraph data was processed using GGIR (version 3.3.6), an open-source R package developed for the processing of multi-day raw actigraph data and derivation of sleep outcomes (24, 25). The GGIR sleep detection algorithm defined sleep based on periods of inactivity, referred to as sustained inactivity bouts (SIBs), which were identified when the wrist’s z-axis angle changed by less than 5° for at least 5 minutes. Because SIBs can occur throughout a 24-hour period and may reflect daytime naps, rest, sedentary activity, or the main nightly sleep period time (SPT), sleep diaries (where available, using the GGIR basic sleep diary format) were used to guide identification of the main sleep period time (SPT). Where sleep diary data were unavailable, the Heuristic algorithm looking at Distribution of Change in Z-Angle (HDCZA) was used to identify the main SPT by selecting the longest SIB period within a 24-hour window, thereby distinguishing the main sleep period from shorter periods such as daytime naps. Sleep duration and other sleep quality measures were derived from movement patterns occurring within the identified SPT-window (24, 26, 27). The following sleep parameters were obtained: Time in bed (TIB) (hours), total sleep time (TST) (hours), wake after sleep onset (WASO, hours), frequency of awakenings (number), and sleep regularity index (SRI, %). Sleep efficiency (SE) was calculated as total sleep time (TST) divided by time in bed, multiplied by 100 (%). All but sleep efficiency (SE) was obtained from the standard GGIR output.

#### Sleep Diary data

Participants received an email with a link to a survey comprising a Consensus Sleep Diary each morning. They were asked to record their previous night bedtime, attempted sleep time, wake times during the night, estimated total duration of nocturnal awakenings, time of final awakening, and final rising time. Participants also rated their overall sleep quality each day on a 5-point Likert scale, ranging from 1 (very poor) to 5 (very good).

#### My SymptoMS web-app data of symptoms

The *My SymptoMS* web-app provided real time assessment of symptom experiences in participants daily lives i.e. ecological momentary assessment (EMA). The intensity of 4 sleep related symptoms were rated: “sleep quality”, “ability to fall asleep”, “ability to stay asleep”, and “excessive daytime sleepiness”, plus up to 11 additional MS symptoms known to be associated with sleep (3). Participants were asked to track MS symptoms other than sleep in *My SymptoMS* if they reported symptom intensity of ≥4/10 at the baseline survey (Table 5). Symptoms were assessed using a 5-point rating scale, from 1 (very poor) to 5 (very good). *My SymptoMS* has a broad range of functions beyond tracking symptoms, including tracking behaviors that might be linked to symptoms, and medication used. Participants were permitted to use these functions, but we only utilised symptom data for this study.

#### Other measures

##### Pittsburgh Sleep Quality Index (PSQI)

Sleep quality over the past month was evaluated at baseline using the 19-item Pittsburgh Sleep Quality Index (PSQI), comprising seven subscales: subjective sleep quality, latency, duration, efficiency, disturbances, medication use, and daytime dysfunction. Subscale scores were summed to yield a global score (0–21), with higher scores indicating poorer sleep (8).

#### Assessing feasibility

As feasibility indicators, we estimated recruitment, study completion, adherence, and data completion rates. Recruitment was assessed by calculating the proportion of eligible individuals versus the number who expressed interest and subsequently enrolled in the study (recruitment rate). Study completion was assessed separately for the actigraphy and *My SymptoMS* components and was defined as the proportion of enrolled participants who completed the study (completion rate).

Adherence to the actigraphy, sleep diary and *My SymptoMS* component was assessed as the percentage of participants who had an acceptable level of adherence (28, 29). Valid actigraphy data on an individual day was defined as at least 2 hours of total sleep time (TST) per night (26). Valid *My SymptoMS* data was defined as recording the intensity of at least one symptom each day. Valid sleep diary data was defined as recording sleep diary information at least one day during the monitoring period.

We defined acceptable adherence as the provision of valid actigraphy or *My SymptoMS* data for ≥80% of the monitoring period (at least 6 valid days of data in each week of monitoring or 17 valid days of data over a 21-day period). Participants were classified as having full adherence if they had valid data available for all 21 study days, partial adherence if they had valid data available for fewer than 21 days, or no data if they had no valid data at all.

Data completion rates for all measures were calculated based on the proportion of participants who submitted valid actigraph, sleep diary or *My SymptoMS* data during week 1, week 2, week 3, and across the entire 21-day monitoring period.

#### Assessing acceptability

Acceptability was evaluated using the final survey, using a combination of quantitative (5-point Likert-scale questions) and qualitative (free-text open-ended) survey questions. Participants’ experience using actigraphs and *My SymptoMS*, their willingness to use these tools in future studies and whether they would recommend them to other PwMS were assessed quantitatively. Open-ended items explored what participants liked and disliked most about using actigraphs and the *My SymptoMS* app and included the following questions: (1) *What did you like best about using the actigraph?* (2) *What did you like least about using the actigraph?* (3) *What did you like best about using My SymptoMS?* and (4) *What did you like least about using My SymptoMS?*

### Sample size consideration

The target sample size (n=50) was selected to provide sufficiently precise estimates of key feasibility outcomes, including recruitment, retention, adherence, acceptability, and optimal monitoring duration. This is also comparable with previous actigraphy research in PwMS (16).

### Statistical analyses

Quantitative data were summarised using descriptive statistics. All analyses were conducted using Stata 19.5/SE (StataCorp, 2023).

#### Quantify day to day variability

To characterise variability in sleep and symptom outcomes, descriptive statistics, including means, standard deviations (SDs), and mean absolute deviation from each participant’s own mean were first calculated for each outcome. To quantify within- and between-person variability, random intercept linear mixed-effects models were fitted. Variance components from these models were then used to estimate within- and between-person SDs and within-person coefficient of variation (CV). Outcomes were also visualised using longitudinal variability graphs.

#### Determine the minimum monitoring duration

To determine the minimum number of nights required to obtain reliable actigraphy-derived sleep estimates, reliability analyses were conducted using intraclass correlation coefficients (ICCs) derived from the fitted models (ICC [1,1]) and the Spearman-Brown formula. For each sleep parameter (e.g., TST, TIB, SE, WASO, and number of awakenings), a single-night intraclass correlation coefficient (ICC), which quantifies the proportion of total variance in repeated measurements attributable to between-participant differences, relative to within-participant variability and measurement error, was estimated. A low single-night ICC indicates a high intra-individual day-by-day variation (30–33). The Spearman-Brown formula was then applied to estimate the number of nights required to achieve predetermined reliability thresholds of ICC ≥0.70 and ICC ≥0.80, assuming stable underlying sleep parameters, comparable night-to-night variability across participants, and independent successive night-to-night deviations (20). Then reliability estimates were plotted to illustrate the relationship between monitoring duration and estimated reliability and to identify the number of nights required to achieve the predetermined reliability thresholds (ICC ≥ 0.70 and ICC ≥ 0.80). The optimal monitoring duration was determined by balancing the reliability of sleep estimates against participant adherence and acceptability, with the shortest monitoring period achieving the prespecified reliability threshold considered optimal. To further assess the accuracy of estimates obtained from shorter monitoring periods, the mean absolute error (MAE) was calculated by comparing the estimated sleep parameters derived from each candidate monitoring duration with the corresponding values obtained from the complete 21-day monitoring period. Lower MAE values indicated closer agreement with the 21-day reference estimates. Actigraph data were processed and each sleep outcomes were derived using GGIR package (version: 3.3.6) in R (24).

### Qualitative data analyses

Qualitative data was used to supplement the quantitative findings. Survey free-text data were analysed manually by two authors (TJ, JC) using thematic analysis in Microsoft Excel, with codes and themes inductively derived from the data (34–36). Responses were coded, and themes were generated inductively to reflect recurring concepts within the data. Once coding was finalised, frequencies were calculated to describe the relative importance of each category.

## RESULTS

### Participant characteristics

Study participants were aged 27 to 74 years and were predominantly female (84%) with relapsing remitting MS (74%) (Table 1). The median duration of MS was 16 years since diagnosis and 24 years since symptom onset.

**Table 1:**
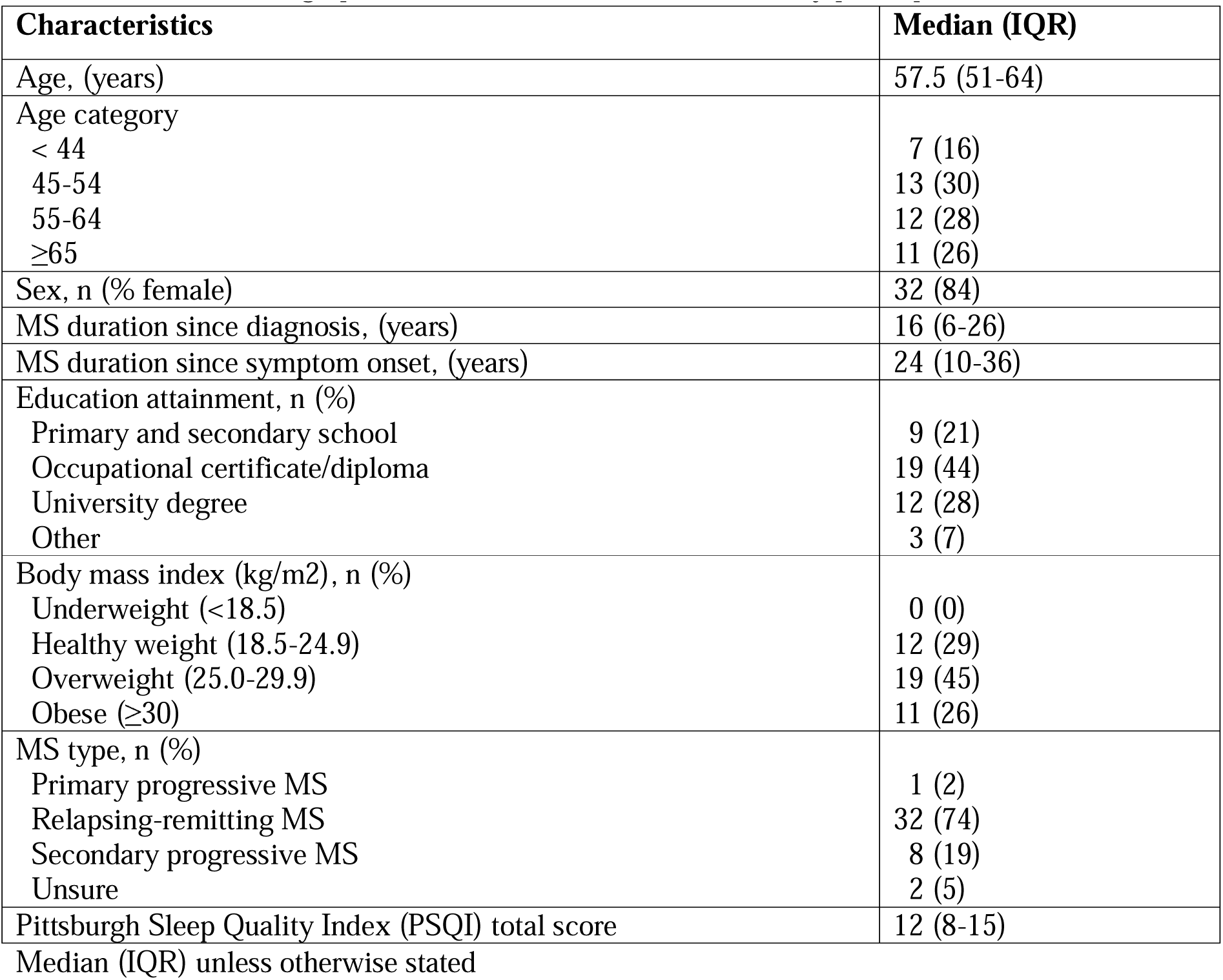
Baseline demographic and clinical characteristics of study participants (N=43).

### Feasibility of using actigraphs and *My SymptoMS*

*Recruitment rate* – Of the 69 people who showed interest in participating and were screened, 52 (75%) were eligible and 43 enrolled (83% of those eligible; overall recruitment rate 62%) (Figure 1).

**Figure 1.**
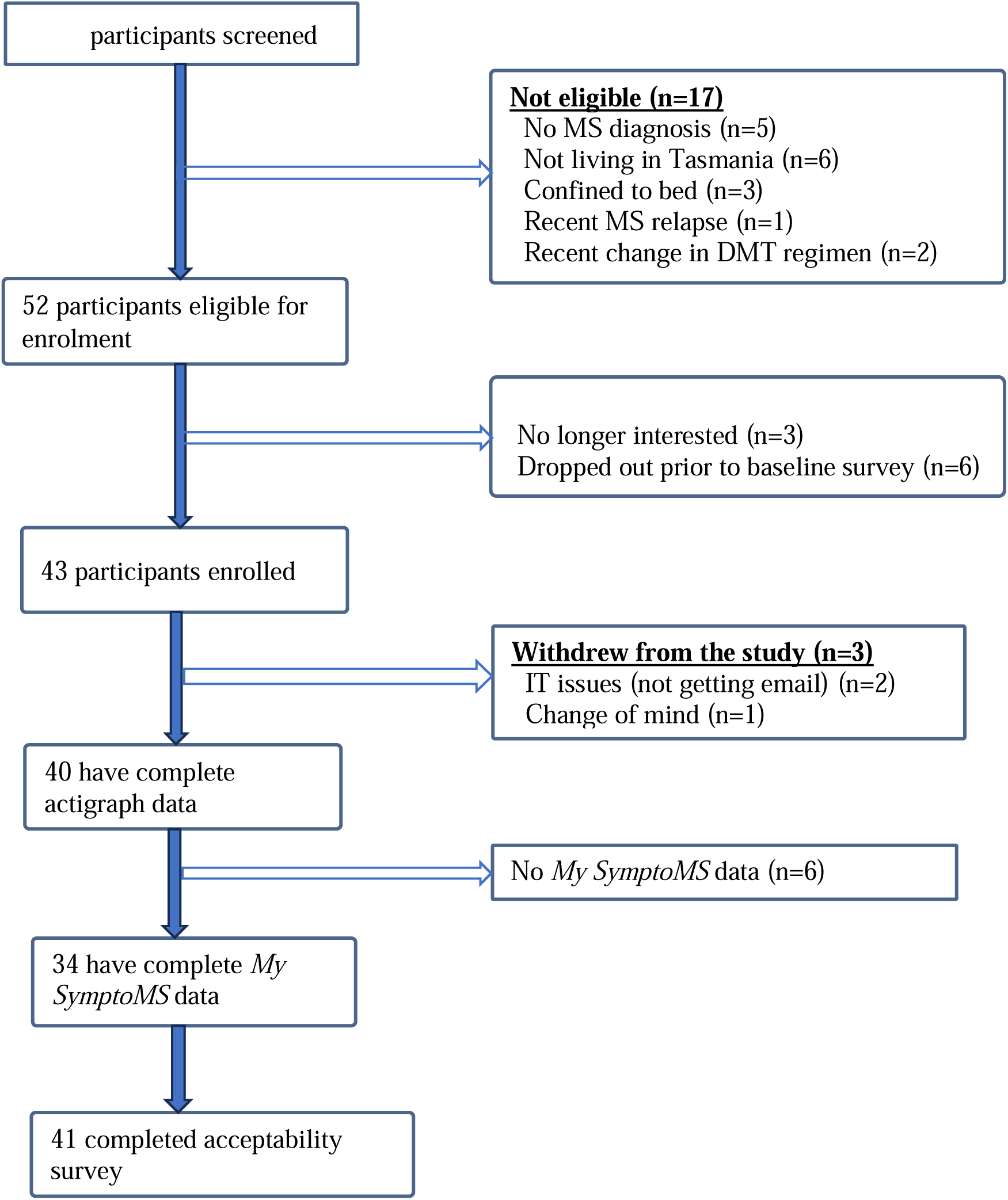
Participant flow diagram. DMT: disease modifying therapy; MS: multiple sclerosis

*Study completion rate* – Of the 43 participants, 40 (93%) completed the actigraphy component and 34 (79%) completed the *My SymptoMS* component (Figure 1).

*Adherence rate* – Adherence was highest during the first two weeks of monitoring but declined during the third week across all measures. Acceptable adherence (≥ 80%) was achieved by 86% of participants for actigraph wear and 81% for sleep diary completion; however, only 65% of participants achieved acceptable adherence to symptom reporting through *My SymptoMS* (Table 2).

**Table 2:** Adherence of using actigraphs, sleep diary, and *My SymptoMS* symptom tracker app in PwMS (N=43).

| Measure | Description | Week 1 (days 1-7) | Week 2 (days 8-14) | Week 3 (days 15-21) | Total (days 1-21) |
|---|---|---|---|---|---|
| Actigraphy | Valid days, mean (SD) | 6.60 (0.96) | 6.70 (0.76) | 6.30 (1.20) | 19.55 (2.59) |
|  | Acceptable adherence (≥80%), n (%) | 36 (84) | 37 (86) | 33 (77) | 37 (86) |
|  | Adherence, n (%)<br>Full adherence<br>Partial adherence<br>No data at all | 31 (72)<br>9 (21)<br>3 (7) | 32 (74)<br>8 (19)<br>3 (7) | 25 (58)<br>15 (35)<br>3 (7) | 21 (53)<br>19 (40)<br>3 (7) |
|  | Data completion, n (%) | 40 (93) | 40 (93) | 40 (93) | 40 (93) |
| Sleep diary | Valid days, mean (SD) | 6.33 (1.87) | 6.35 (1.61) | 6.03 (2.03) | 18.70 (4.91) |
|  | Acceptable adherence (≥80%), n (%) | 35 (81) | 36 (84) | 33 (77) | 35 (81) |
|  | Adherence, n (%)<br>Full adherence<br>Partial adherence<br>No data at all | 34 (79)<br>4 (9)<br>5 (12) | 29 (67)<br>9 (21)<br>5 (12) | 28 (65)<br>9 (21)<br>6 (14) | 23 (54)<br>16 (37)<br>4 (9) |
|  | Data completion, n (%) | 38 (88) | 38 (88) | 37 (85) | 39 991) |
| *My SymptoMS* | Valid days, mean (SD) | 5.23 (2.69) | 5.20 (2.89) | 4.58 (2.73) | 14.98 (8.05) |
|  | Acceptable adherence (≥80%), n (%) | 28 (65) | 30 (70) | 22 (51) | 28 (65) |
|  | Adherence, n (%)<br>Full adherence<br>Partial adherence<br>No data at all | 22 (51)<br>13 (30)<br>9 (21) | 24 (56)<br>7 (16)<br>12 (28) | 12 (28)<br>19 (46)<br>12 (28) | 7 (16)<br>27 (63)<br>9 (21) |
|  | Data completion, n (%) | 35 (81) | 31 (72) | 31 (72) | 34 (79) |

Full adherence: was defined as 7 valid days of data per week (or 21 total days), and partial adherence as 1-6 valid days per week (or 1-20 total days). Valid actigraphy data were defined as at least 2 hours of actigraph-assessed total sleep time per night. Valid My SymptoMS data were defined as recording the intensity of at least one symptom a day; ≥80% means having valid data for at least 6 days/week or 17 days/ 21 days.

**Table 3:** Acceptability of using actigraphs and *My SymptoMS* symptom tracking app among PwMS (N=41).

| **Questions on using actigraphs** | **Answer** | **n (%)** |
|---|---|---|
| 1. How was your experience of using the actigraph overall? | Very good/Excellent<br>Good<br>Fair/Poor | 23 (56)<br>16 (39)<br>2 (5) |
| 2. Would you use an actigraph again, in another research study? | Would use it again<br>Neutral<br>Would prefer not to use it again / Not applicable | 34 (85)<br>6 (15)<br>0 (0) |
| 3. If you stopped using the actigraph before the full study period (21 days), what was the main reason for this? | I took the actigraph off and forgot to put it back on<br>Didn't like wearing it / uncomfortable<br>21 days was too long<br>Other (specify)<br>Wore actigraph <21 days but did not provide response | 3 (18)<br>0 (0)<br>1 (6)<br>4 (23)<br>9 (53) |
| 4. Do you already use a wearable device that assesses sleep, e.g. Apple Watch? | Yes | 21 (52) |
| 5. How likely is it that you would want to use a commercially available smart watch to track your sleep? | Likely /Extremely likely<br>Maybe<br>Maybe not/ Prefer not to | 24 (60)<br>9 (22)<br>7 (18) |
| **Questions on using *My SymptoMS*** | **Answer** | **n (%)** |
| 1. How was your experience of using *My SymptoMS* overall? | Excellent/ Very good<br>Good<br>Fair/ Poor | 23 (56)<br>12 (29)<br>6 (15) |
| 2. Using *My SymptoMS* to assess symptoms daily was----------------? | Far too often<br>A little too often<br>Fine<br>Not applicable | 1 (2.5)<br>7 (17)<br>32 (78)<br>1 (2.5) |
| 3. If you say, "far too often" or "a little too often", how often would you prefer to assess symptoms? | Every other day<br>Weekly<br>Only when the symptoms bother me<br>Only when something changes with my health (e.g. started new medication) | 1 (12.5)<br>1 (12.5)<br>5 (62.5)<br>1 (12.5) |
| 4. If you did not use *My SymptoMS* for the full 21 days, why did you not use *My SymptoMS*? You can provide more than one answer. Choose all options that apply to you. | It took too much time<br>I did not like that it was a website and not an app.<br>I needed more reminders<br>I forgot to use it<br>I had enough information after a shorter period of time<br>Some days I had difficulties logging in<br>I prefer to track my symptoms in another way<br>I found it too difficult to do<br>I didn't want to know what my symptoms were / I already know the pattern of my symptoms | 8 (30)<br>5 (18)<br>5 (18)<br>3 (12)<br>2 (7)<br>2 (7)<br>1 (4)<br>1 (4)<br>0 (0) |
| 5. Would you use *My SymptoMS* to manage your MS symptoms in your everyday life, outside this research study? | Likely /Extremely likely<br>Maybe<br>Maybe not/ Prefer not to | 8 (20)<br>16 (41)<br>15 (39) |
| 6. How would you feel about using *My SymptoMS* in another research study? | Would use it again<br>Neutral<br>Would prefer not to use it again | 30 (75)<br>8 (20)<br>2 (5) |
| 7. How likely are you to recommend using *My SymptoMS* to other people with MS? | Likely /Extremely likely<br>Maybe<br>Maybe not/ Prefer not to | 20 (52)<br>15 (38)<br>4 (10) |

*Data completion rate* – This was highest for actigraphy (93%), followed by sleep diary (91%) and *My SymptoMS* (79%) (Table 2).

### Acceptability of using actigraphs and *My SymptoMS*

#### Quantitative results

User experience of actigraphs was excellent, with 95% of participants reporting a good to excellent experience, and 85% reporting they would use it again in another research study (Table 4). The most common reason for discontinuing use of the actigraph before study completion was removing the monitor and forgetting to put it back on (18%). More than half of the participants (52%) had previously used commercially available smartwatches, with 60% of participants reporting intentions (likely / extremely likely) to use a commercially available smartwatch to assess sleep in the future.

**Table 4:** Within- and between-person variability of actigraphy-assessed sleep outcomes across the 21-day monitoring period in PwMS.

| Outcome | Mean (SD) | Mean within-person deviation | Between-person SD | Within-person SD | ICC | Within-person CV (%) |
|---|---|---|---|---|---|---|
| Total sleep time (h) | 6.96 (1.16) | 0.95 | 1.10 | 1.25 | 0.44 | 18 |
| Time in bed (h) | 8.56 (1.03) | 1.04 | 0.96 | 1.43 | 0.31 | 17 |
| Sleep efficiency (%) | 81.86 (8.73) | 6.61 | 8.30 | 9.59 | 0.43 | 12 |
| Wake after sleep onset (h) | 1.60 (0.84) | 0.68 | 0.79 | 1.01 | 0.38 | 63 |
| Awakenings (number) | 14.61 (4.50) | 2.95 | 4.35 | 3.92 | 0.55 | 27 |
| Wear time (h) | 21.84 (3.64) | 1.57 | 3.44 | 3.07 | 0.56 | 14 |

ICC: Intraclass correlation coefficients; CV: Coefficient of variation; h: hour; PwMS: People with MS

User satisfaction with *My SymptoMS* was high, with 85% of respondents rating their experience as good to excellent. Most participants felt that the daily symptom assessment schedule was appropriate (78%). However, a small group (20%, n=8) felt the assessments were too frequent. Among those participants, the preferred alternative was to track symptoms only when symptoms bothered them. Others preferred less frequent scheduled assessments, such as every other day or weekly, or using the tool only when their health status changed.

Most participants (65%) tracked 1 to 5 MS symptoms, with the majority (87%) of participants considering the number of symptoms assessed using *My SymptoMS* was about right. Of participants who stopped tracking symptoms, the most common reason was that it took too much time (30%), they needed more reminders or forgot to use it (30%), or they did not like that it was a website rather than a traditional app (18%). However, most (75%) participants reported being willing to use *My SymptoMS* again in another research study. Most participants did not want to use *My SymptoMS* to track MS symptoms in their everyday life (80%), although half (52%) would recommend using *My SymptoMS* to other people with MS.

#### Qualitative results

A total of 1898 words of free-text data were collected across the four open-ended questions about the actigraph and *My SymptoMS*. Overall, the qualitative data provided further contextualisation to the quantitative findings (Supplementary Table 1).

Regarding wear and use of the actigraphs, we identified two main themes from the free-text data: 1. Easy to wear and use; and 2. Some technical, functional and cosmetic issues.

Regarding the first theme, participants generally reported that the monitor was simple and comfortable to wear. Most participants indicated that the device required little to no input, often becoming unnoticeable in daily life saying that it was *‘easy to wear’ ‘lightweight’* and *‘non-invasive’*.

More specifically, regarding ease of use, commenters stated, “*It didn’t require any input from me, just leave it on*.” (ID: 48, female) *“It was just like wearing a normal watch. It was there with you always.”* (ID: 78, female)

However, despite this general acceptability of the actigraph, some participants also reported some technical, functional, and cosmetic concerns (theme 2), particularly in the earlier stages of using the monitor. Some participants described the monitor as ‘bulky’, chunky” or “ugly”. Others reported discomfort associated with the wristband, including skin irritation.

One participant said: *“It was a bit chunky and cumbersome.”*

Participants also identified some functional limitations with water proofing, particularly the need to remove the monitor for showering or swimming.

One participant said:

> *“Having to take it off for swimming and shower - I sometimes found it hard to get back on with minor dexterity issues”*

Others expressed a desire for additional features, such as a time display and access to feedback on their sleep data. This was reflected in comments such as:

> *“It would be good to see the data”* (ID: 60, female); *“It needs to have the time on it! I kept looking at it for the time and everyone kept asking me what the time [was].”* (ID: 101, female).

These concerns did not affect usability when technical issues were resolved.

We identified two main themes from the free-text data regarding use of *My SymptoMS*: 1. ease of use, and 2. insight into symptoms. Regarding the first theme, most participants generally reported that the app was simple and easy to use. These participants described the app as simple and efficient, with comments such as “easy to use,” and “quick and efficient.” Participants described the app as a: *“very easy interface to use, that worked well on my phone.” (*ID: 48, female); “*My SymptoMS is a good clear visual platform to track symptoms and view trends and patterns clearly.”* (ID: 108, female).

However, some participants reported initial setup challenges or navigation difficulties, including that it was “confusing to initially set up”, or “tricky to navigate the cursor.”

One participant said:

> *“It was tricky to navigate the cursor from left to right until you figured that you needed to click off the centre.”* (ID: 92, female).

In addition, some participants experienced challenges maintaining consistent engagement, noting issues with recall and adherence, including “*hard to remember how I slept the night before”* and *“forgot to use it sometimes”*.

The second theme, insight into symptoms, reflected the app’s value in increasing awareness of their symptoms, encouraging reflection on daily experiences and participants emotional discomfort around results. One participant reported that:

> *“It made you think about your symptoms on a daily basis and monitor them”*.

Some participants described how monitoring their symptoms helped them identify patterns, particularly in relation to sleep and symptom fluctuation. One participant said:

> *“It was very interesting keeping track of my sleeping, and I have identified some things that are impacting on the nights my sleep was poor.”*

However, not all experiences were positive, with some participants expressing discomfort in engaging with their symptoms so frequently. One participant described this by saying

> *“I did not particularly like thinking about all my symptoms daily and lack of sleep”*.

Overall, participants reported positive experiences with both actigraphs and *My SymptoMS*. Actigraphs were generally perceived as comfortable, easy to wear and requiring minimal effort, while *My SymptoMS* was viewed as simple, user-friendly and valuable for tracking symptoms and helped participants to gain greater awareness of their symptoms and sleep patterns. However, some participants reported challenges including the monitor’s size, lack of visual feedback and limitations with water-related activities, as well as difficulties with setting up *My SymptoMS*. Despite these concerns, both tools were considered acceptable and usable by most participants.

### Longitudinal variability of sleep and symptom measures across the study period

Across the 21-day monitoring period, both actigraphy-measured sleep outcomes and *My SymptoMS*-derived sleep and symptom measures showed marked between-person variability as well as substantial within-person (night-to-night) fluctuations (Table 4 and Supplementary Figures 1; Table 5).

For total sleep time, the mean absolute deviation from a participant’s own mean was 0.95 hours (57 minutes). On average, total sleep time varied by 18% around each participant’s typical sleep duration (within-person coefficient of variation = 18%). Similar patterns were observed across the other actigraphy-derived sleep outcomes (Table 4). The greatest variation was observed for wake after sleep onset (63%). For *My SymptoMS* assessed sleep quality, the mean absolute deviation from a participant’s own mean was 0.74, with sleep quality varied by 32% around each participant’s average sleep quality (within-person coefficient of variation = 32%). Comparable levels of variability were observed for the remaining *My SymptoMS* assessed sleep and symptom outcomes (Table 5). The mean and standard deviation of all outcomes remained stable across the study period (Supplementary Tables 2 and 3).

**Table 5:**
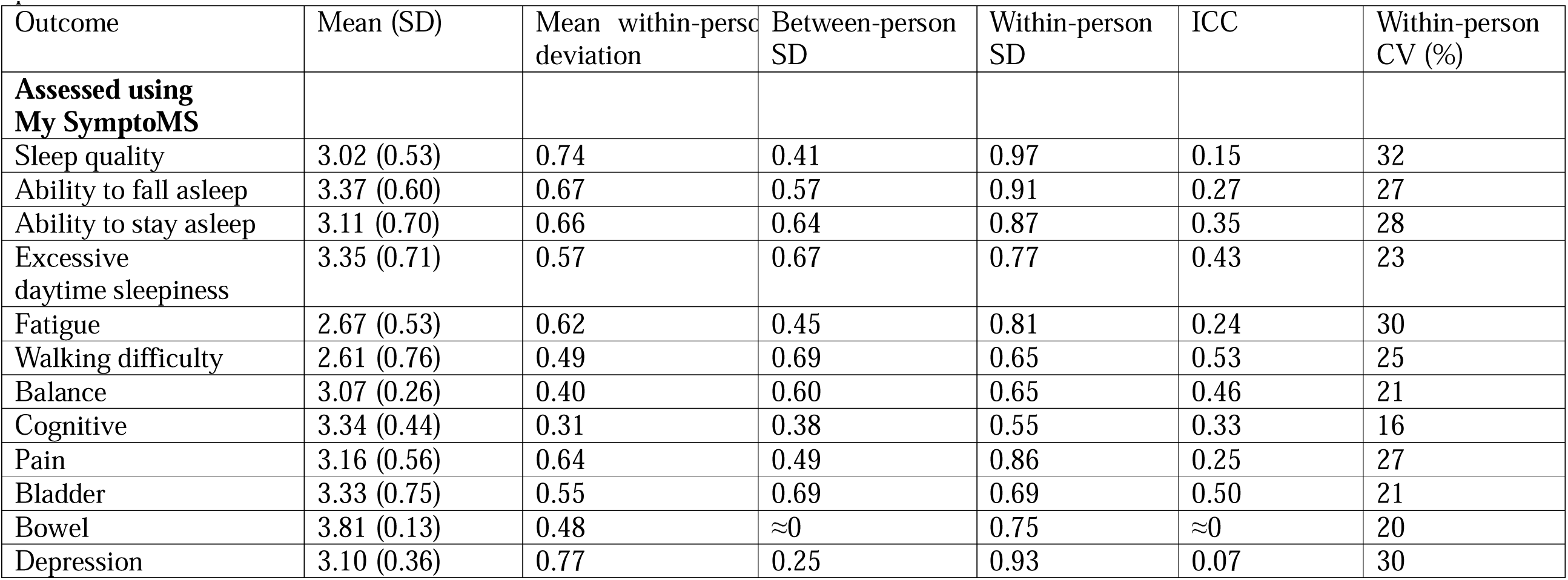
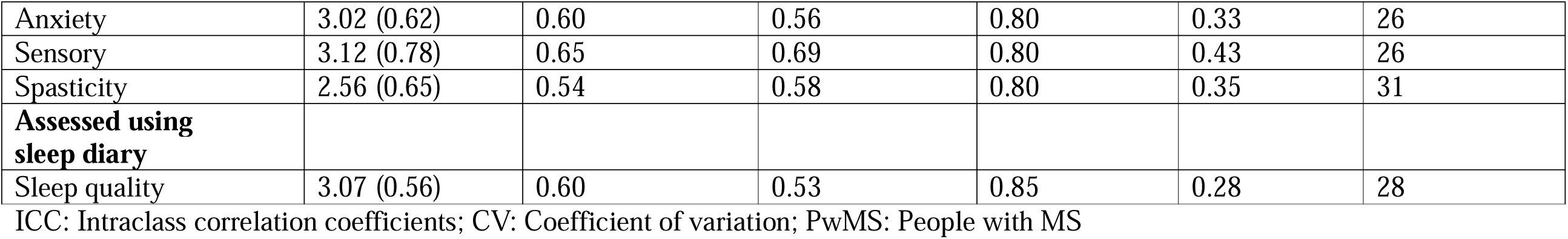
Within- and between-person variability of *My SymptoMS*-assessed sleep and symptom outcomes across the 21-day monitoring period in PwMS.

| Outcome | Mean (SD) | Mean within-perso[illegible] deviation | Between-person SD | Within-person SD | ICC | Within-person CV (%) |
|---|---|---|---|---|---|---|
| **Assessed using My SymptoMS** |  |  |  |  |  |  |
| Sleep quality | 3.02 (0.53) | 0.74 | 0.41 | 0.97 | 0.15 | 32 |
| Ability to fall asleep | 3.37 (0.60) | 0.67 | 0.57 | 0.91 | 0.27 | 27 |
| Ability to stay asleep | 3.11 (0.70) | 0.66 | 0.64 | 0.87 | 0.35 | 28 |
| Excessive daytime sleepiness | 3.35 (0.71) | 0.57 | 0.67 | 0.77 | 0.43 | 23 |
| Fatigue | 2.67 (0.53) | 0.62 | 0.45 | 0.81 | 0.24 | 30 |
| Walking difficulty | 2.61 (0.76) | 0.49 | 0.69 | 0.65 | 0.53 | 25 |
| Balance | 3.07 (0.26) | 0.40 | 0.60 | 0.65 | 0.46 | 21 |
| Cognitive | 3.34 (0.44) | 0.31 | 0.38 | 0.55 | 0.33 | 16 |
| Pain | 3.16 (0.56) | 0.64 | 0.49 | 0.86 | 0.25 | 27 |
| Bladder | 3.33 (0.75) | 0.55 | 0.69 | 0.69 | 0.50 | 21 |
| Bowel | 3.81 (0.13) | 0.48 | ≈0 | 0.75 | ≈0 | 20 |
| Depression | 3.10 (0.36) | 0.77 | 0.25 | 0.93 | 0.07 | 30 |
| Anxiety | 3.02 (0.62) | 0.60 | 0.56 | 0.80 | 0.33 | 26 |
| Sensory | 3.12 (0.78) | 0.65 | 0.69 | 0.80 | 0.43 | 26 |
| Spasticity | 2.56 (0.65) | 0.54 | 0.58 | 0.80 | 0.35 | 31 |
| **Assessed using sleep diary** |  |  |  |  |  |  |
| Sleep quality | 3.07 (0.56) | 0.60 | 0.53 | 0.85 | 0.28 | 28 |

ICC: Intraclass correlation coefficients; CV: Coefficient of variation; PwMS: People with MS

### Optimal duration of using actigraphs and *My SymptoMS* to get reliable sleep data

For every 7 days of wear, study participants provided an average of 6.6 nights of data. Overall, reliability increased as more nights of monitoring were included, while mean absolute error, which reflects the average magnitude of differences between estimates from shorter monitoring periods and the 21-day reference period, decreased (Table 6). Actigraphy derived sleep outcomes reached acceptable reliability (ICC ≥ 0.70) within 2-6 nights, whereas longer monitoring periods (4-9 nights) were required to achieve very good reliability (ICC ≥ 0.80). These findings suggest that approximately two weeks of monitoring provides reliable estimates for most sleep measures (Table 6). The Spearman-Brown formula shows how reliability of averaged measurements is expected to increase as a function of number of nights of monitoring (Figures 2 and 3).

**Figure 2.**
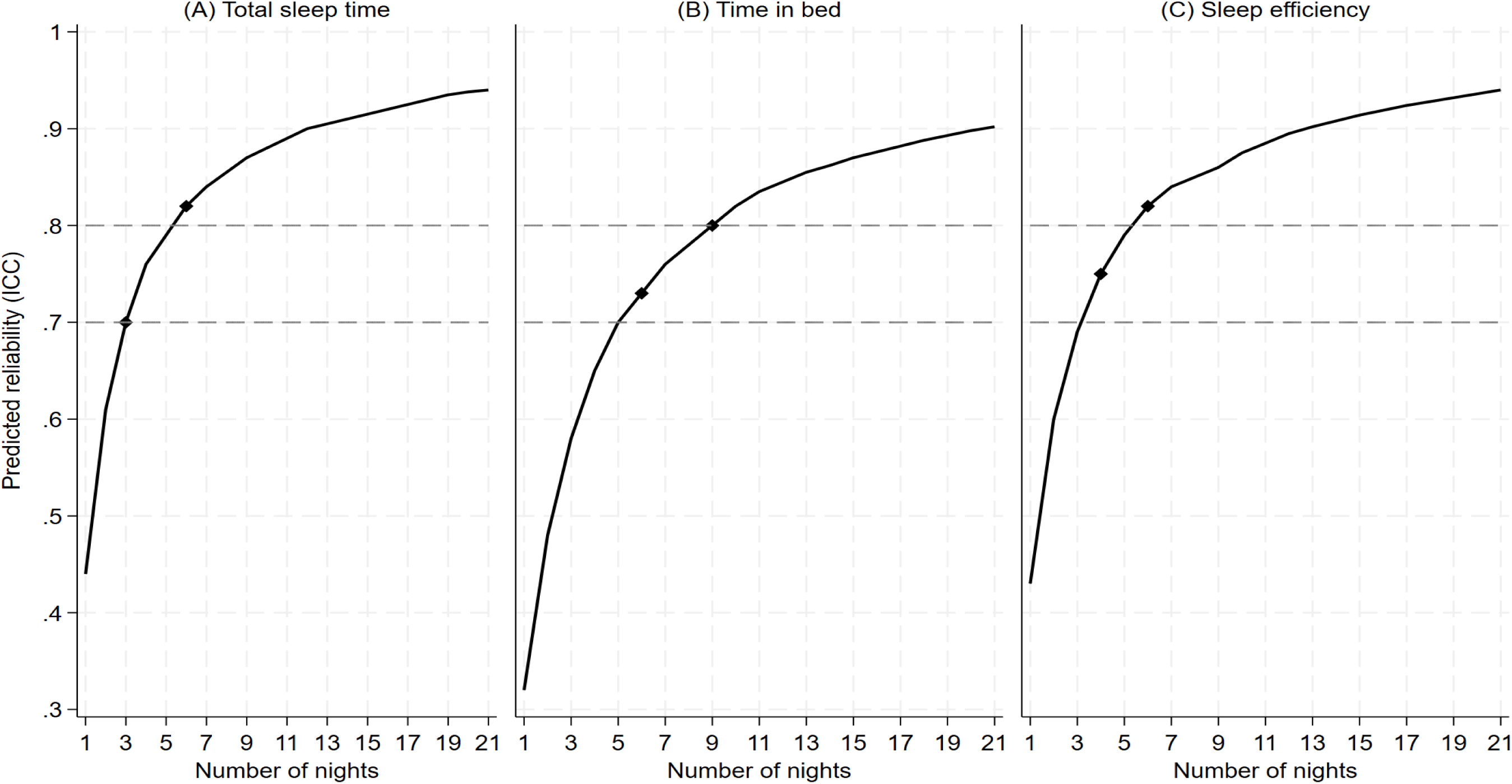
Predicted reliability (ICC (1, k)) as a function of monitoring duration for total sleep time, time in bed, and sleep efficiency. Predicted ICCs were calculated using the Spearman-Brown prophecy formula: where ICC(1,1) represents the single-night ICC and k is the number of monitoring nights. Dashed horizontal lines indicate ICC thresholds of 0.70 and 0.80. Rectangles indicate the minimum number of nights required to achieve each threshold.

**Figure 3.**
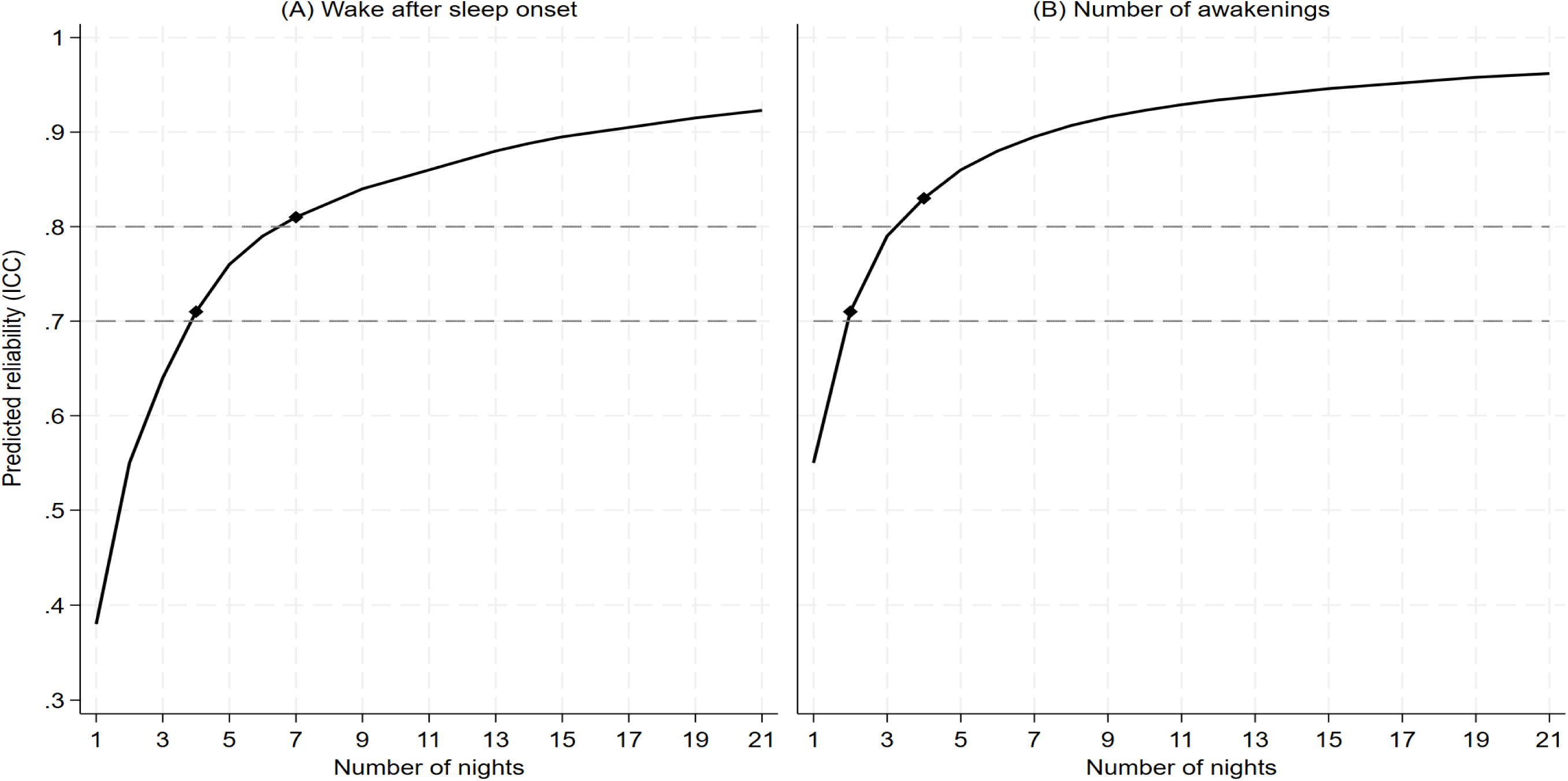
Predicted reliability (ICC (1, k)) as a function of monitoring duration for wake after sleep onset and number of awakenings. Predicted ICCs were calculated using the Spearman-Brown prophecy formula: where ICC(1,1) represents the single-night ICC and k is the number of monitoring nights. Dashed horizontal lines indicate ICC thresholds of 0.70 and 0.80. Rectangles indicate the minimum number of nights required to achieve each threshold.

**Figure 4.**
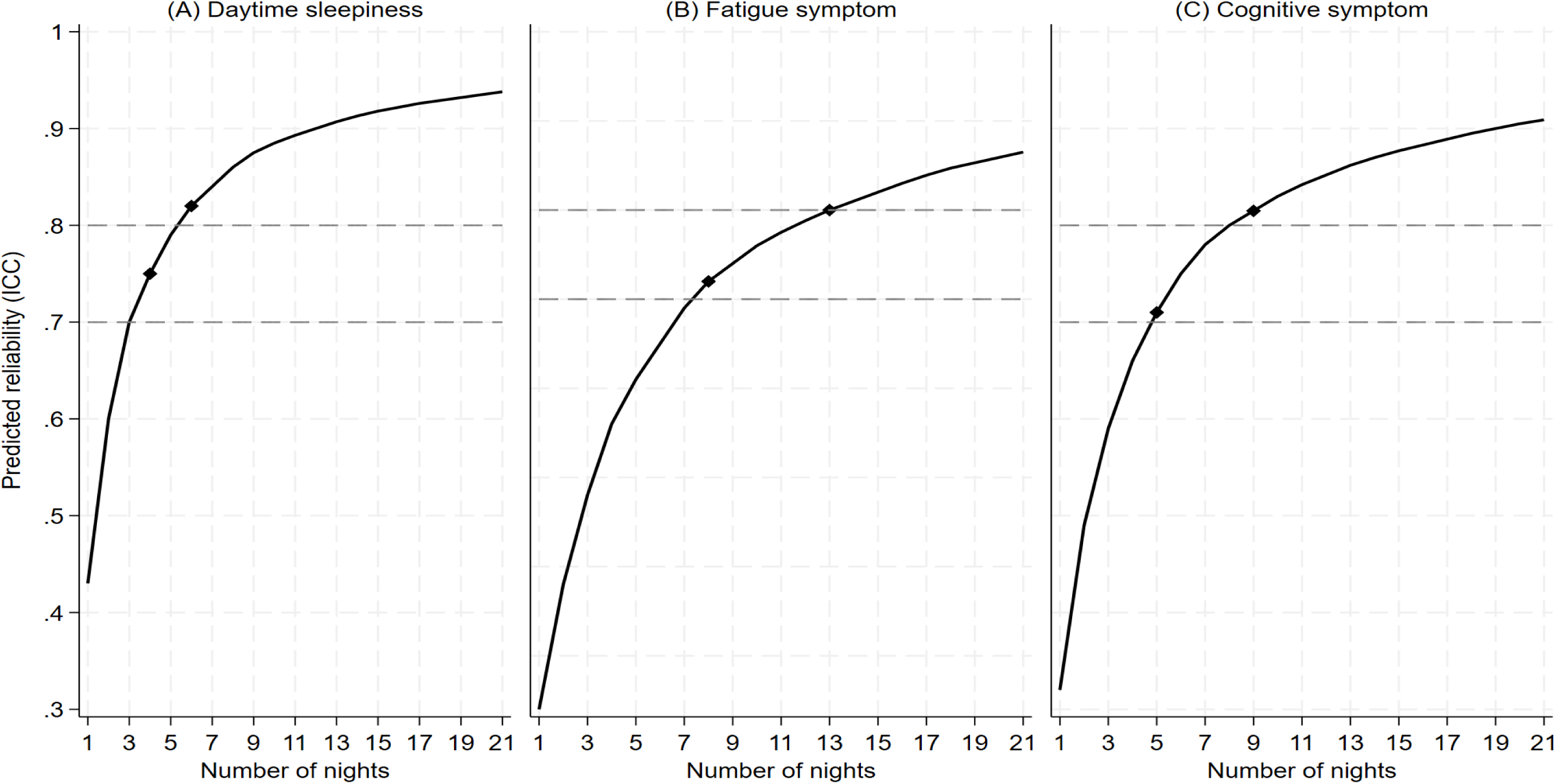
Predicted reliability (ICC (1, k)) as a function of monitoring duration for daytime sleepiness, fatigue, and cognitive symptoms. Predicted ICCs were calculated using the Spearman-Brown prophecy formula: where ICC(1,1) represents the single-night ICC and k is the number of monitoring nights. Dashed horizontal lines indicate ICC thresholds of 0.70 and 0.80. Rectangles indicate the minimum number of nights required to achieve each threshold.

**Table 6.**
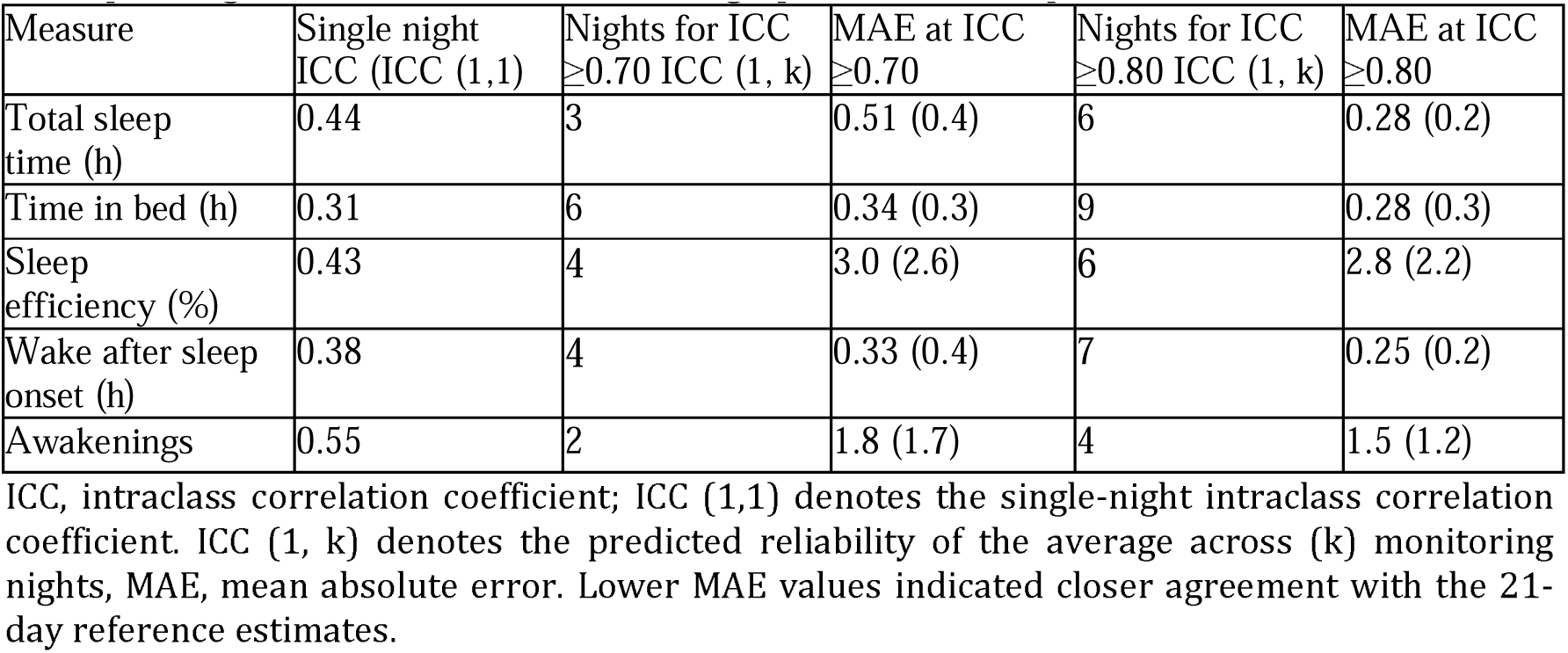
Minimum number of nights required to achieve reliability thresholds, and corresponding mean absolute errors for actigraph-assessed sleep measures.

Similarly, most *My SymptoMS* derived outcomes can be estimated reliably within one to two weeks of monitoring, although sleep quality, depression and bowel symptoms may require longer assessment periods (Table 7 and Supplementary figure 4). We assessed sleep quality both in the daily sleep diary and using *My SymptoMS*. In both measures, participants rated their sleep quality using a five-point response scale, and identical wording (see Methods). Despite the similarity in the construct assessed and the response anchors used, ICC was much higher in sleep quality assessed using the sleep diary, suggesting that data collection may require fewer days of assessment when using a more traditional survey rather than a symptom tracking app.

**Table 7.** Minimum number of nights required to achieve reliability thresholds, and corresponding mean absolute errors for MS symptoms.

| Measure | Number of people who tracked | Single night ICC (ICC (1,1) | Nights for ICC ≥0.70 ICC (1, k) | MAE at ICC ≥0.70 | Nights for ICC ≥0.80 ICC (1, k) | MAE at ICC ≥0.80 |
|---|---|---|---|---|---|---|
| **Assessed using *My SymptoMS*** |  |  |  |  |  |  |
| Sleep quality | 19 | 0.15 | 14 | 0.13 (0.1) | 23 | - |
| Ability to fall asleep | 24 | 0.27 | 7 | 0.62 (0.5) | 11 | 0.55 (0.5) |
| Ability to stay asleep | 26 | 0.35 | 5 | 0.25 (0.2) | 8 | 0.21 (0.2) |
| Excessive daytime sleepiness | 22 | 0.43 | 4 | 0.20 (0.2) | 6 | 0.18 (0.2) |
| Fatigue symptom | 19 | 0.24 | 8 | 0.20 (0.2) | 13 | 0.14 (0.1) |
| Pain symptom | 11 | 0.25 | 8 | 0.25 (0.2) | 13 | 0.15 (0.1) |
| Walking difficulty | 8 | 0.53 | 3 | 0.31 (0.2) | 4 | 0.17 (0.1) |
| Balance and coordination | 16 | 0.46 | 3 | 0.30 (0.2) | 5 | 0.22 (0.2) |
| Spasticity | 9 | 0.35 | 5 | 0.22 (0.1) | 8 | 0.14 (0.1) |
| Sensory | 6 | 0.43 | 4 | 0.35 (0.2) | 6 | 0.28 (0.2) |
| Cognitive symptom | 6 | 0.33 | 5 | 0.21 (0.1) | 9 | 0.07 (0.1) |
| Depression symptom | 8 | 0.07 | 33 | - | 56 | - |
| Anxiety symptom | 10 | 0.33 | 5 | 0.21 (0.2) | 9 | 0.20 (0.2) |
| Bladder symptom | 10 | 0.50 | 3 | 0.34 (0.1) | 5 | 0.22 (0.2) |
| Bowel symptom | 4 | ≈0 | - | - | - | - |
| **Assessed using sleep diary** |  |  |  |  |  |  |
| Sleep quality | 39 | 0.28 | 7 | 0.16 (0.2) | 11 | 0.13 (0.1) |

Lower MAE values indicated closer agreement with the 21-day reference estimates.

## DISCUSSION

This study demonstrated that actigraphy and ecological momentary assessment of MS symptoms is feasible and acceptable in PwMS, with participants willing to wear actigraphs and track symptoms for up to two weeks. Ten to 14 days of monitoring appeared sufficient to overcome the day-to-day variability and obtain very good reliability for most measures. The majority of participants reported positive experiences of using both actigraphs and *My SymptoMS*, with most rating their experience as good to excellent and expressing willingness to use these tools in future research studies. Actigraphs were perceived as simple to use and comfortable to wear, with minimal concerns regarding functionality or appearance, while *My SymptoMS* was generally considered easy to use. However, some participants reported fatigue and discomfort with the daily frequency of symptom reporting used in the study.

The actigraph demonstrated high levels of acceptability and adherence. Feasibility indicators showed high completion rates and sustained adherences over the first two weeks of the monitoring period, indicating that participants were generally willing and able to wear the device for an extended duration. User experience ratings were similarly favourable, with most participants reporting a good to excellent experience using the actigraph and willingness to use it in future research studies. These quantitative findings were strongly supported by the qualitative data, in which participants frequently described the monitor as being "just like wearing a watch" and “requiring minimal effort to use”.

Sleep diaries required the participant to complete a daily electronic survey (vs the ‘set and forget’ tool that actigraphs are). Completion adherence for the diary was excellent even into the second week. This indicates that participants were able to accommodate brief daily diary entries within their routines. These findings support continued use of sleep diaries alongside objective sleep measures.

*My SymptoMS* presented a different pattern. Although overall acceptability was favourable, adherence was lower than that observed for the actigraph, with 21% not submitting any data, and completion declining substantially during the third week of monitoring. Qualitative findings provide important insight into these trends. Once participants overcame any barriers to using MySymptoMS and started tracking symptoms, they generally found *My SymptoMS* easy to use. However, some participants reported burden associated with daily symptom recording and indicated that the continuous focus on symptoms become onerous over time. Others suggested that fewer assessments would be more favourable.

The observed decline in adherence, together with qualitative reports of fatigue, suggests that participant burden, rather than issues related to the usability of the application, was the primary factor limiting sustained engagement with *My SymptoMS*. This contrasts with adherence to the sleep diary, which remained relatively high despite also requiring daily completion. Unlike the sleep diary, which involved completing a brief daily survey, *My SymptoMS* required participants to actively log in and record their symptoms on an ongoing basis.

We assessed one symptom (sleep quality) using both *MySymptoMS* and the daily sleep diary REDCap survey, using similar wording and response options. ICC was substantially higher in sleep quality assessed using the sleep diary (vs *My SymptoMS*), suggesting that data collection may require fewer days of assessment when using a more traditional survey rather than a symptom tracking app.

The substantial day-to-day variability observed across actigraphy-derived sleep outcomes is consistent with previous research demonstrating considerable night-to-night fluctuations in actigraphy-assessed sleep duration and sleep efficiency among healthy sleepers (37), highlighting the importance of using repeated assessments when studying sleep patterns. Similarly, *My SymptoMS* assessed sleep and symptom outcomes showed substantial day-to-day variability, which is consistent with the day-to-day fluctuation commonly observed in MS symptoms(6).

Most sleep outcomes reached acceptable reliability (ICC ≥ 0.70) after only a few nights of monitoring, whereas longer monitoring periods were required to achieve higher levels of reliability (ICC ≥ 0.80). This suggests that 7-8 nights may be sufficient for epidemiological studies but if actigraphs are used in a clinical trial context where reliability needs to be higher, 10-14 days may be required. Our findings on the optimal monitoring duration of actigraphs are consistent with previous research demonstrating that multiple nights of monitoring are required to obtain reliable sleep estimates, although the optimal number of nights varies according to the sleep outcome and population studied. Lau et al. reported that 3 and 5 nights were required to achieve good (ICC=0.6) and very good (ICC= 0.8) reliability respectively for weekly estimates of total sleep time from a consumer wearable tracker (21). Our results can also be compared with those of Aili et al., who investigated the reliability of actigraphy and sleep diary measures in healthy working adults (20). They found that more than seven nights were required for reliable estimates of actigraphy-derived total sleep time, at least five nights for sleep efficiency, and six nights for self-reported sleep measures. Consistent with these findings, we observed that reliable estimates for most sleep outcomes required approximately one to two weeks of monitoring. These numbers of nights reflect the requirements for obtaining reliable estimates of average sleep measures rather than sleep variability (18). Together, these findings suggest that while a small number of nights may be sufficient to estimate some sleep parameters, longer monitoring periods are required to obtain stable estimates across a broader range of sleep outcomes, particularly in clinical populations such as PwMS, and especially when the results might be used to assess efficacy of therapeutic interventions.

Future studies could improve participant engagement by providing clearer instructional materials for *My SymptoMS*, integrating symptom surveys directly into REDCap to minimise the need to switch between platforms, and using less bulky actigraphs, preferably with a time-display function, to improve comfort and convenience during extended monitoring.

### Strength and limitations

A key strength of this study is that it addresses an important methodological and person-centred knowledge gap by determining the monitoring duration required to obtain reliable sleep and symptom estimates in PwMS, using a sample size that is comparable to or exceeds previous actigraphy studies in PwMS (17). The study also employed a novel combination of objective and ecological assessment methods, including actigraphy, daily symptom monitoring, sleep diaries and validated questionnaires over 21 days. The mixed-methods design strengthened the findings by integrating the quantitative adherence data with participants experiences, providing a comprehensive understanding of both feasibility and user burden. These findings have practical implications for the design of future studies and clinical trials. Another strength was assessment of one symptom using two different methods, allowing comparison of approaches to symptom measurement and providing insight into which method may be more appropriate for collecting symptom data in future studies.

Several limitations should be acknowledged. First, adherence to *My SymptoMS* was relatively stable during the first two weeks (around 50%) but declined during the third week, meaning that conclusions about sustained engagement over longer periods may be limited. However, this itself represents an important finding, highlighting the burden associated with intensive daily symptom monitoring and help identify practical limits for participant engagement in research studies. Second, while the sample size itself is large in the context of similar studies, not all participants tracked all MS symptoms. This was by design to limit participant burden but did result in different numbers of individuals tracking each symptom. However, several of the symptoms tracked by only a few people e.g. sensory symptoms, had ICC’s comparable to symptoms tracked by higher numbers of participants, suggesting that both number of individuals tracking and the within person variability of each symptom are important factors in the reliability of symptom tracking over time. Finally, the algorithms used for classifying sleep were validated in healthy people. As PwMS may experience nocturnal movements due to pain or muscle spasms, the actigraph could misclassify these movements as wake. Thus, actigraphs could systematically underestimate sleep in PwMS compared to healthy controls.

## Conclusion

Using actigraphs and symptom trackers is feasible and acceptable to PwMS, with two weeks the longest feasible period. Participants found actigraphs and symptom trackers easy to use and were willing to use them in future research. Two weeks of monitoring provides reliable estimates for most sleep and symptom measures.

## Data Availability

The data underlying this study are not publicly available but may be made available upon reasonable request to the corresponding author, subject to institutional approval and a Data Transfer Agreement.

## Author Contributions

T.J. and L.L.L. led the conceptualization and project design. Data management was undertaken by T.J., and L.L.L., while statistical analysis was conducted by T.J. with support from M.B. All authors contributed to the interpretation of results. The manuscript was drafted by T.J., L.L.L., and I.v.d.M., and all authors critically revised it for important intellectual content. Supervision was provided by C.H., I.v.d.M., and L.L.L. All authors reviewed and approved the final version for submission and take responsibility for maintaining research integrity throughout the study.

## Availability of data

The data that support the findings of this study are available from the corresponding author upon reasonable request.

