## Supplementary Table 1 for "How long is enough? Optimal duration and acceptability of sleep and symptom monitoring in people with MS: a mixed-methods study"

Supplementary Table 1: Verbatim quotes for themes on participants experience of using

activity-monitors and MySymptoMS symptom tracker app.

| Domain | Theme | Selected verbatim quotes that support the themes |
| --- | --- | --- |
| Activity monitor | Easy to wear and use  (n= 25) | “G*reat and comfy to wear*”; (ID: 54, Male)  “*Just like wearing a watch*”; (ID:66, Female)  “*It was fine to sleep in and easy to wear”; (ID:104, Female)*  *“no need to do anything”; (ID:100, Female)*  *“I liked being part of the study” (ID:95, Female)* |
|  | Cosmetic and functional limitations  (n=13) | *“Didn't like taking it off to shower.”; (ID:56, Female)*  *"The band on the monitor was irritating";(ID:60, Female)*  *“It was a little chunky”; (ID:89, Male)*  *“lol I lost count of the number of times I looked at the activity monitor for the actual time.”* *(ID:55, Female)* |
| *My SymptoMS* | Ease of use (n= 30) | *“it was really easy to complete”; (ID:75, Female)*  *“easy to login, efficient & quick”; (ID:100, Female)*  *“was an easy tick and flick”; (ID:78, Female)*  *“It was well set out, and once set up easy to use”; (ID:86, Female)*  *“sliding scale was difficult”; (ID:81, Female)*  *“confusing to initially setup. felt it wasn't very user friendly” (ID:76, Female)* |
|  | Insight into symptoms (n=12) | *“made me think of my daily activities” (ID:103, Female)*  *“got you thinking more about your symptoms on a daily basis”;* *(ID:76, Female)*  *“it proved to me that there is no change”* *(ID:82, Male)*  *“I was very hesitant to see what the results would show”* *(ID:40, Female)* |
