## Supplementary Table 2 for "How long is enough? Optimal duration and acceptability of sleep and symptom monitoring in people with MS: a mixed-methods study"

Supplementary Table 2. Actigraphy derived sleep outcomes in PwMS by week and overall (N=40).

| **Sleep outcome** | **Mean ± SD** | | | | | |  |
| --- | --- | --- | --- | --- | --- | --- | --- |
|  | **Participants** | **Week 1** | **Participants** | **Week 2** | **Participants** | **Week 3** | **Overall** |
| Time in bed (hours) | 40 | 8.6 (1.2) | 40 | 8.6 (1.1) | 40 | 8.5 (1.3) | 8.6 (1.1) |
| Total sleep time (hours) | 40 | 7.0 (1.2) | 40 | 7.0 (1.1) | 40 | 6.9 (1.4) | 7.0 (1.2) |
| Sleep efficiency (%) | 40 | 81.8 (8.3) | 40 | 81.9 (8.6) | 40 | 82.0 (11.5) | 81.7 (8.7) |
| Wake after sleep onset (hours) | 40 | 1.6 (0.8) | 40 | 1.6 (0.9) | 40 | 1.5 (1.1) | 1.6 (0.8) |
| Number of awakenings (n) | 40 | 14.7 (4.8) | 40 | 14.6 (4.8) | 40 | 14.5 (4.7) | 14.6 (4.5) |
| Sleep regularity index (%) | 39 | 48.5 (15.6) | 40 | 48.2 (16.6) | 40 | 46.2 (15.9) | 47.5 (15.0) |
| Total daily wear time (hours) | 40 | 20.9 (3.5) | 40 | 22.3 (3.8) | 40 | 22.3 (4.1) | 21.8 (3.6) |

n: number; SD = standard deviation.
