## Supplementary Table 3 for "How long is enough? Optimal duration and acceptability of sleep and symptom monitoring in people with MS: a mixed-methods study"

Supplementary Table 3. *My SymptoMS* derived sleep and MS symptom mean scores in PwMS by week and overall (N=34).

| **Symptoms** | **Mean ± SD** | | | | | |  |
| --- | --- | --- | --- | --- | --- | --- | --- |
|  | **Participants** | **Week 1** | **Participants** | **Week 2** | **Participants** | **Week 3** | **Overall** |
| **Assessed using *My SymptoMS*** |  |  |  |  |  |  |  |
| Sleep quality | 19 | 3.0 (0.6) | 18 | 3.0 (0.7) | 18 | 2.9 (0.5) | 3.0 (0.5) |
| Ability to fall asleep | 24 | 3.3 (0.7) | 23 | 3.4 (0.7) | 23 | 3.3 (0.7) | 3.4 (0.6) |
| Ability to stay asleep | 26 | 3.1 (0.7) | 25 | 3.2 (0.8) | 25 | 3.0 (0.7) | 3.1 (0.7) |
| Excessive daytime sleepiness | 22 | 3.4 (0.8) | 21 | 3.2 (0.8) | 21 | 3.5 (0.7) | 3.3 (0.7) |
| Fatigue | 19 | 2.6 (0.6) | 18 | 2.6 (0.5) | 18 | 2.7 (0.6) | 2.7 (0.5) |
| Walking difficulty | 8 | 2.6 (0.9) | 8 | 2.8 (0.8) | 8 | 2.5 (0.7) | 2.6 (0.8) |
| Balance | 16 | 3.2 (0.8) | 14 | 3.0 (0.6) | 14 | 3.1 (0.7) | 3.1 (0.7) |
| Cognitive | 6 | 3.3 (0.4) | 5 | 3.5 (0.5) | 5 | 3.4 (0.5) | 3.3 (0.4) |
| Pain | 11 | 3.3 (0.5) | 10 | 3.1 (0.6) | 11 | 3.1 (0.8) | 3.2 (0.6) |
| Bladder | 10 | 3.3 (0.7) | 10 | 3.5 (0.8) | 10 | 3.5 (0.8) | 3.4 (0.7) |
| Bowel | 4 | 3.6 (0.6) | 4 | 3.7 (0.5) | 4 | 4.1 (0.2) | 3.8 (0.1) |
| Depression | 8 | 3.1 (0.5) | 8 | 3.2 (0.3) | 8 | 3.0 (0.7) | 3.1 (0.4) |
| Anxiety | 10 | 3.1 (0.7) | 10 | 3.0 (0.7) | 10 | 2.9 (0.7) | 3.0 (0.6) |
| Sensory | 6 | 3.1 (0.9) | 6 | 3.1 (0.8) | 6 | 3.1 (0.9) | 3.1 (0.8) |
| Spasticity | 9 | 2.6 (0.7) | 8 | 2.7 (0.6) | 8 | 2.5 (0.9) | 2.6 (0.7) |
| **Assessed using sleep diary** |  |  |  |  |  |  |  |
| Sleep quality | 39 | 3.0 (0.6) | 38 | 3.1 (0.7) | 37 | 3.1 (0.6) | 3.1 (0.6) |
