## Supplementary Figure 1 for "How long is enough? Optimal duration and acceptability of sleep and symptom monitoring in people with MS: a mixed-methods study"

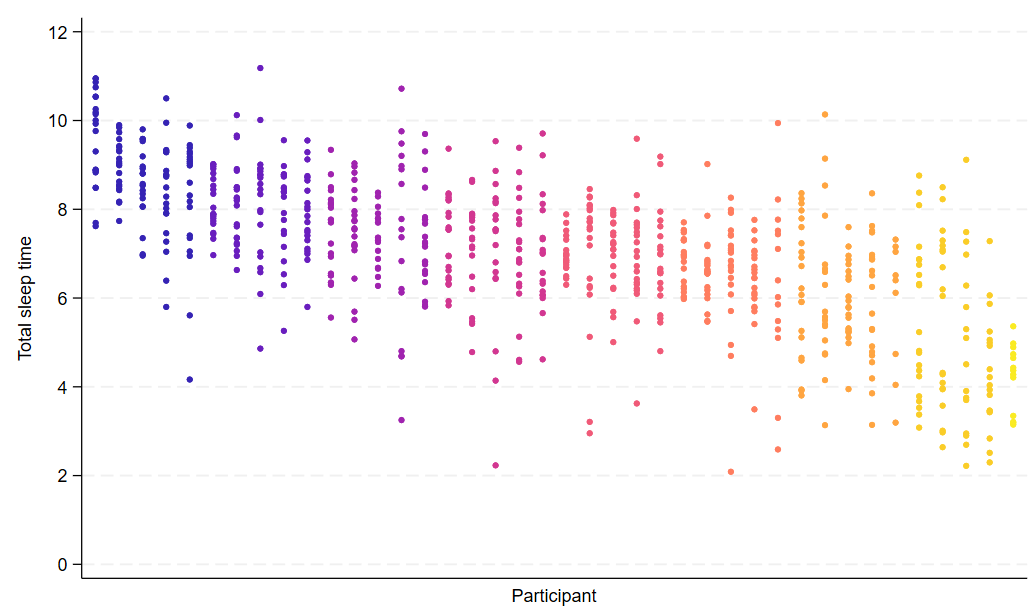

Supplementary Figure 1. Within- and between-participant variability in total sleep time across 21-days. Participants ordered by magnitude of sleep duration (high to low), with each vertical line representing the daily sleep duration of one participant.
