## Supplementary Figure 2 for "How long is enough? Optimal duration and acceptability of sleep and symptom monitoring in people with MS: a mixed-methods study"

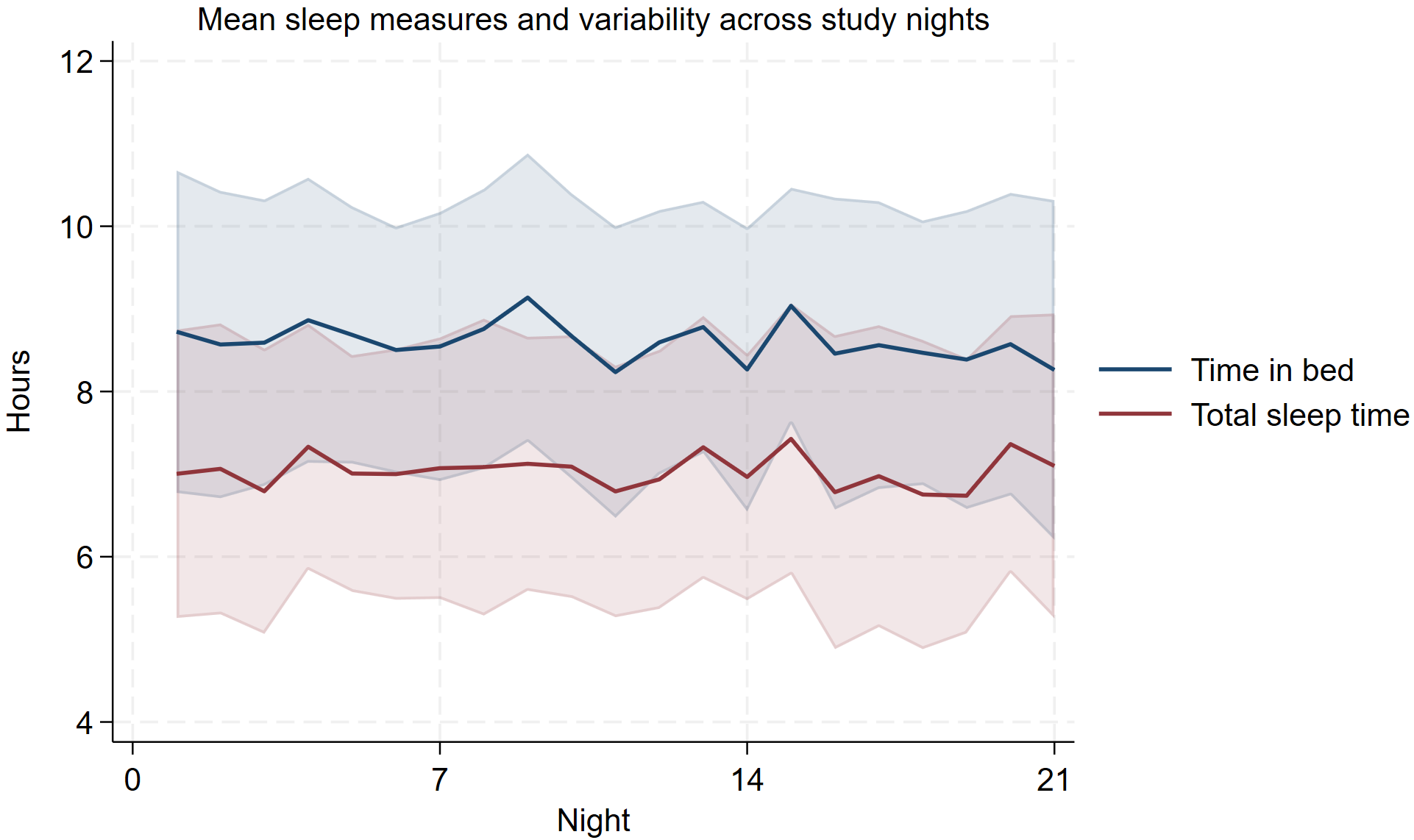

Supplementary Figure 2. Longitudinal trajectories of mean time in bed and mean total sleep time across study nights. Solid lines represent nightly mean values. Shaded regions indicate ±1 standard deviation around the mean.
